# The Illusion of Protection: Accumulating Kindergarten MMR Vaccination Deficits Across U.S. States and the Loss of Measles Elimination, 2019-2026

**DOI:** 10.64898/2026.12.03.26369526

**Authors:** Caroline Andrew, Tahidu Alhassana, Oluwaseyi Owaseye

## Abstract

**Background:** The loss of U.S. measles elimination status in November 2026 underscores the limitations of national vaccination averages for identifying geographic prevention gaps. We quantified kindergarten measles, mumps, and rubella (MMR) coverage shortfalls relative to a 95% benchmark, their accumulation across successive school-entry cohorts, and their ecological association with reported measles burden.

**Methods:** We linked publicly available Centers for Disease Control and Prevention kindergarten vaccination data and jurisdiction-level measles surveillance with U.S. Census population estimates. The primary descriptive period was 2019-2020 through 2025-2026. Estimated vaccination deficits were calculated as kindergarten enrollment multiplied by the positive difference between the 95% benchmark and documented MMR coverage, expressed as proportions. A balanced panel included 44 jurisdictions with seven complete school-year records. Potentially achievable coverage (PAC) was used to estimate gaps beyond reported exemptions. Exploratory year-specific negative binomial regression models related prior school-year coverage to reported measles counts during 2024-2026, using population offsets. Profile-likelihood confidence intervals and likelihood-ratio tests were used; missing exemption values were examined in sensitivity analyses.

**Results:** National MMR coverage declined from 95.2% to 92.4%. In 2025-2026, 39 of 49 jurisdictions (79.6%) were below the benchmark, corresponding to approximately 111,512 additional documented vaccinations required to reach the benchmark. In the balanced panel, annual shortfalls increased from 32,193 to 108,054 (235.6%), yielding an estimated seven-cohort deficit of 570,849. The deficit per 100 kindergartners rose from 0.85 to 3.07. PAC-based gaps accounted for an estimated 47.3% of incomplete documented coverage in 2025-2026. Through November 24, 2026, each percentage-point reduction in prior kindergarten MMR coverage was associated with higher reported measles incidence (incidence rate ratio [IRR], 1.16; 95% confidence interval [CI], 1.01-1.34). In the exploratory mutually adjusted complete-case model (46 jurisdictions), nonmedical exemptions were positively associated with reported incidence (IRR, 1.27; 95% CI, 1.03-1.61), whereas the PAC-based gap was not clearly associated (IRR, 1.08; 95% CI, 0.91-1.30).

**Conclusions:** National coverage averages conceal substantial and increasingly widespread historical immunization shortfalls. Monitoring enrollment-weighted vaccination deficits alongside coverage and exemption indicators may support more targeted school-entry immunization and catch-up efforts. Historical shortfalls do not measure current biological susceptibility, and ecological associations cannot establish causation.

## Introduction

National immunization coverage is indispensable for evaluating vaccination programs, but it does not describe the spatial distribution of protection. Measles illustrates this distinction particularly clearly: localized clusters of undervaccinated children can sustain transmission despite high coverage elsewhere [1]. The U.S. outbreaks of 2019 and early 2025 demonstrated the consequences of underimmunization in close-knit communities [2, 3]. On 17 November 2026, the Pan American Health Organization (PAHO) announced the loss of U.S. measles elimination status following evidence of continuous transmission for at least 12 months [4]. By 24 November 2026, the Centers for Disease Control and Prevention (CDC) had reported 6,039 confirmed cases, including 18 among international visitors, compared with 2,289 in 2025 [5]. The resurgence underscores the need to assess not only average coverage but also the magnitude and distribution of prevention gaps.

The World Health Organization recommends two doses of measles-containing vaccine [6]. U.S. kindergarten vaccination surveillance provides an established measure of documented school-entry immunization. National MMR coverage declined from 95.2% in 2019–2020 to 92.4% in 2025–2026 [7]. The prepandemic assessment documented coverage near 95% [8], whereas the following two assessments showed further deterioration [9, 10]. Coverage remained near 93% in 2022–2023 and fell again in 2023–2024 [11, 12]. The 2023–2024 report was subsequently corrected [13]. Independently, immunization information system data from 10 U.S. jurisdictions documented disruption of routine vaccine delivery in 2020 and insufficient subsequent catch-up [14]. The percentage of children vaccinated and the absolute number of additional vaccinations needed to reach a benchmark answer different planning questions. A populous jurisdiction with a modest percentage-point shortfall may require more vaccinations than a smaller jurisdiction with lower coverage. Coverage above a benchmark in one jurisdiction cannot directly compensate for a shortfall in another.

Vaccine refusal and exemptions have long been associated with vaccine-preventable disease risk [15, 16]. However, exemptions do not explain all incomplete school-entry vaccination. CDC distinguishes documented MMR coverage from potentially achievable coverage (PAC), which estimates coverage if nonexempt children not up to date were vaccinated [11, 12]. This distinction permits an administrative assessment of opportunities beyond reported exemptions. Neither measure identifies individual biological susceptibility or establishes the reason vaccination is incomplete.

Recent research has quantified geographic variation in MMR coverage and nonmedical exemptions [17]. Simulation research has evaluated the potential reemergence of vaccine-eliminated diseases under declining coverage [18]. A November 2026 preprint specifically examines state-level MMR coverage, exemptions and measles incidence during 2024–2026, including models of contextual factors and outbreak concentration [19]. The present analysis addresses a complementary question by examining enrollment-weighted benchmark-relative deficits across successive kindergarten cohorts and their distribution among a fixed panel of states. PAC-based gaps and exploratory incidence models complement this assessment.

The objectives were to (1) quantify the magnitude and geographic distribution of state-level MMR shortfalls relative to a 95% coverage benchmark; (2) estimate the accumulated shortfall across seven consecutive kindergarten cohorts using a balanced jurisdiction panel; (3) characterize the portion of incomplete coverage represented by PAC-based gaps; and (4) explore associations between preceding school-year coverage and subsequent jurisdiction-reported measles incidence.

## Materials and methods

### Study design and data sources

We conducted a longitudinal ecological analysis of the 50 U.S. states and the District of Columbia using three aggregate data sources: CDC SchoolVaxView vaccination coverage and exemption data, CDC measles cases by reporting jurisdiction, and Vintage 2025 U.S. Census Bureau population estimates [5, 7, 20]. The vaccination and measles CSV snapshots were obtained on December 2, 2026. The vaccination file contained 8,753 records and 11 fields; the measles file contained 52 reporting jurisdictions and three calendar-year case-count columns. The historical vaccination series extended from 2009–2010 to 2025–2026, but the primary longitudinal analysis was restricted to seven cohorts from 2019–2020 through 2025–2026. The 2026 case-count observation ended November 24, 2026; totals were not annualized.

### Data preparation and eligibility

We extracted records labeled MMR, representing 902 records before geographic restriction, and checked uniqueness of geography–school-year keys. We restricted analysis to the 50 states and District of Columbia, excluding separate city vaccination records to avoid possible overlap with state records. Missing or nonnumeric coverage values were retained as missing; valid estimates had to fall between 0% and 100%, and enrollment denominators had to be positive. All observed jurisdiction–year combinations were retained in an explicit grid. Annual descriptive analyses included jurisdictions with available values for the relevant measures. The balanced analysis included only jurisdictions with valid coverage and enrollment in all seven school years. No missing vaccination estimates were imputed.

For case counts, New York City and the remainder of New York State were combined into a single state record, consistent with the separate reporting jurisdictions described by CDC [5]. Cases among international visitors reported separately in national totals were not included in the state-level dataset. The final case grid contained 153 state–calendar-year records. We linked the state-level outcomes to vaccination data from the school year ending in the preceding calendar year (2022–2023 for 2024; 2023–2024 for 2025; 2024–2025 for 2026). This alignment provides temporal ordering of aggregate measures but does not establish individual exposure history.

### Vaccination coverage shortfalls and geographic inequality

Let p(s,t) be documented MMR coverage expressed as a proportion and N(s,t) be kindergarten enrollment in jurisdiction s and school year t. The positive shortfall was G(s,t) = max[0, 0.95 − p(s,t)]. We estimated the absolute deficit as D(s,t) = N(s,t) × G(s,t). A jurisdiction at or above the benchmark contributed zero, not a negative value. Deficits were summed across eligible jurisdictions; standardized deficits per 100 kindergartners were calculated as 100 × ΣD(s,t)/ΣN(s,t). Estimates were derived from published rounded percentages, with rounding applied only when presenting results. The 95% benchmark is a programmatic coverage target, not a guarantee of measles elimination or an estimate of effective population immunity. The 95% school-entry target is consistent with the benchmark used in CDC reporting [11].

The seven-cohort historical deficit was the sum of annual deficits among the same 44 jurisdictions with complete records. This quantity describes missed coverage relative to a benchmark at successive school-entry assessments; it does not track individuals, account for later catch-up vaccination, or estimate the current susceptible population. To characterize concentration, we calculated the Gini coefficient of absolute jurisdiction deficits and the share contributed by the five largest deficits. The Gini coefficient ranges from zero (equal absolute deficits) toward one (greater concentration), and reflects both population size and coverage differences. We present balanced-panel estimates to separate changing concentration from changes in jurisdiction availability.

### Potentially achievable coverage and exemptions

The PAC-based gap was calculated as reported PAC minus documented MMR coverage in percentage points. We retained nonnegative gaps only when PAC was no greater than 100% and its enrollment denominator matched the MMR denominator. Multiplying this gap by enrollment and dividing by 100 yielded an estimated count of children represented by the PAC-based gap. The estimated number not up to date was enrollment multiplied by one minus documented coverage. The share of incomplete coverage represented by the PAC gap was calculated using the same eligible jurisdictions in the numerator and denominator. These quantities are administrative estimates; exemption measures may refer to any required vaccine, not MMR specifically [12, 13]. Missing exemption values were retained in the primary analysis; alternative zero assumptions were evaluated separately.

### Statistical analysis

We summarized national CDC estimates, jurisdiction-specific coverage, enrollment-weighted deficits, and geographic concentration. National published estimates were distinguished from reconstructed jurisdiction-weighted estimates. Sensitivity analyses evaluated 90%, 95%, and 97% benchmarks and restricted the latest cohort to jurisdictions meeting alternative surveyed-enrollment thresholds. The latter restrictions assess sensitivity to reporting coverage but do not constitute a formal survey-quality assessment.

Reported case rates were calculated per million total residents using Census population estimates for 2024 and 2025; the 2025 estimate served as the population denominator for the incomplete 2026 period. Spearman correlations evaluated monotonic associations between prior MMR coverage and case rates. We fitted separate negative binomial regressions for each calendar year, with jurisdiction case counts as the dependent variable, the signed difference between 95% and prior coverage (in percentage points) as the predictor, and log resident population as an offset. The signed difference was used in these regressions to preserve variation above the benchmark, unlike the nonnegative descriptive deficit. Poisson Pearson dispersion was assessed before fitting negative binomial models. We report IRRs, 95% profile-likelihood CIs and likelihood-ratio test p-values, re-estimating the dispersion parameter in constrained and reduced models on identical observations. These unadjusted ecological models were exploratory and do not estimate individual vaccine effectiveness.

Secondary 2026 models examined nonmedical exemptions and PAC-based gaps separately and jointly using a common complete-case sample. Sensitivity scenarios assigned zero to missing nonmedical exemption estimates in California and New York, then additionally Maine; these were assumptions rather than verified observed zeros. Observed exemption values were retained. Sensitivity analyses excluded the largest case-contributing state and separately New York and Texas. Leave-one-jurisdiction-out analyses were restricted to the fitted sample. We assessed Pearson and deviance residuals, approximate Cook’s distances and exploratory Moran’s I for Pearson residuals using symmetrized four-nearest-centroid weights and 999 permutations. The main analyses were conducted in R version 4.5.3 using base R and MASS version 7.3-65. One failed profile-likelihood confidence bound was recovered by independent numerical maximization of the negative binomial likelihood in Python/SciPy, with dispersion re-estimated during profiling. No multiplicity adjustment was applied; all inference is exploratory.

## Results

### Coverage trends and annual deficits

The official national MMR coverage estimate declined by 2.8 percentage points, from 95.2% in 2019–2020 to 92.4% in 2025–2026. In the latest school year, coverage and enrollment were available for 49 jurisdictions; Kansas and Montana did not contribute valid coverage estimates. Of these 49 jurisdictions, 39 (79.6%) fell below 95%, compared with 28 of 48 (58.3%) in 2019–2020. Latest coverage ranged from 75.2% in Idaho to 98.9% in West Virginia. Across 3,692,432 kindergartners in eligible jurisdictions, the estimated shortfall was 111,512 vaccinations, or 3.02 per 100 kindergartners. Figure 1 shows the longer national coverage series, and Figure 2 displays the latest jurisdiction-level distribution.

**Figure 1.**
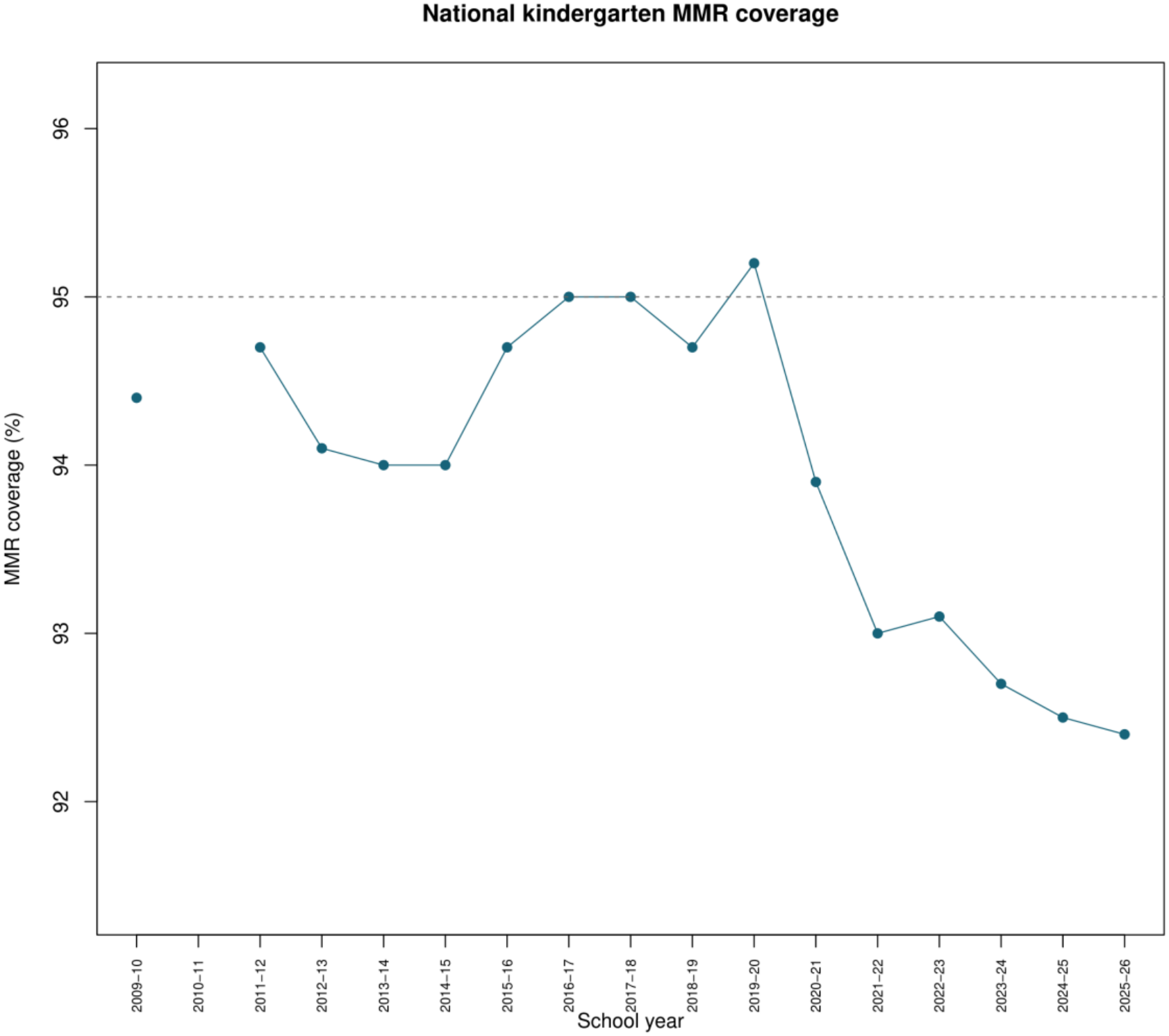
National kindergarten MMR coverage, 2009–2010 through 2025–2026. The dashed horizontal line denotes the 95% coverage benchmark; unavailable national estimates are not plotted.

**Figure 2.**
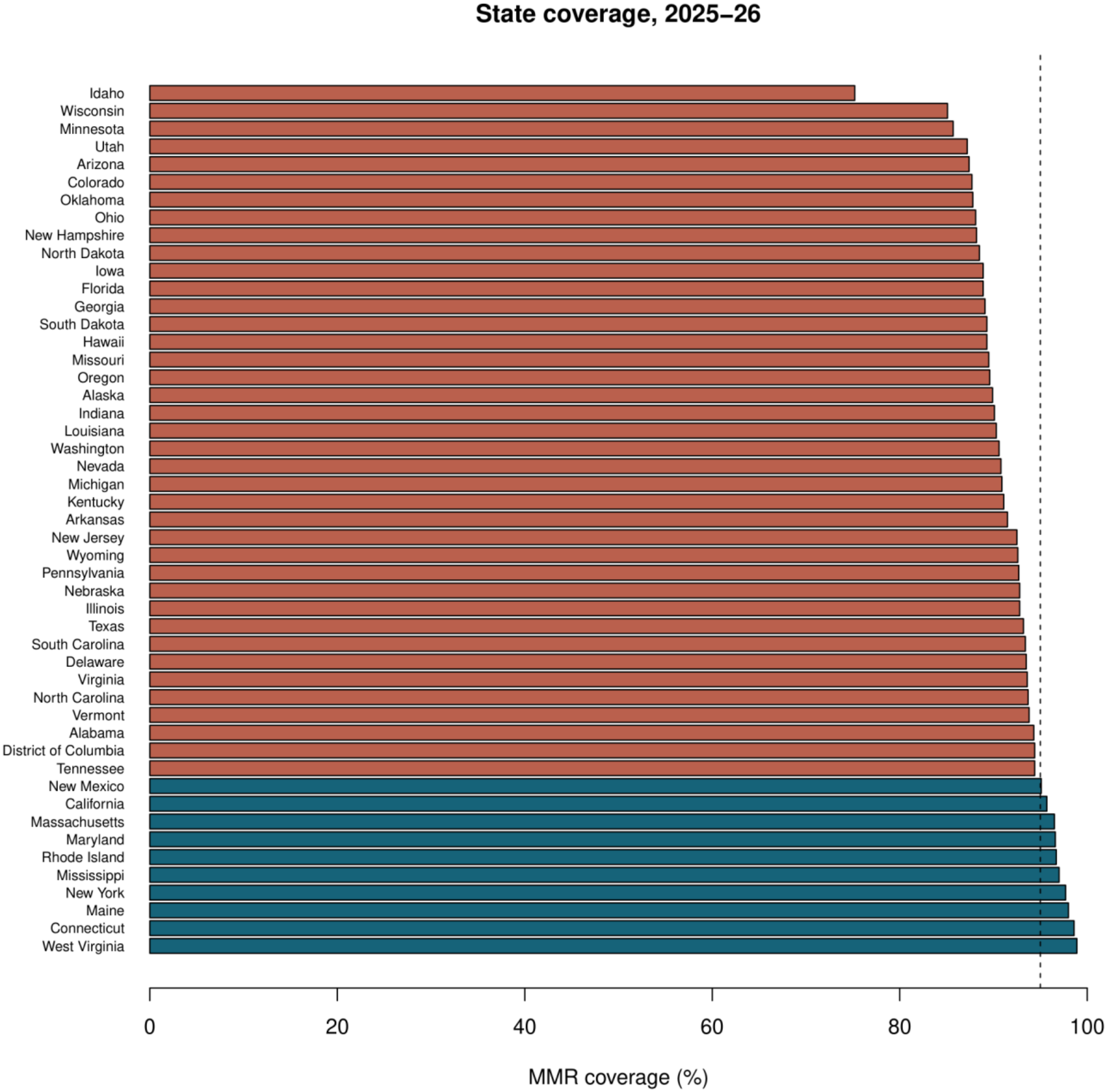
Documented kindergarten MMR coverage across 49 eligible U.S. jurisdictions, 2025–2026. Red bars indicate coverage below 95%; blue bars indicate coverage at or above the benchmark. Kansas and Montana lack valid estimates.

### Accumulation and geographic concentration

In the balanced 44-jurisdiction panel, annual deficits increased from 32,193 in 2019–2020 to 108,054 in 2025– 2026, a 235.6% increase. The standardized shortfall increased from 0.85 to 3.07 per 100 kindergartners, indicating that changing enrollment alone did not account for the increase. Summing all seven cohort-specific deficits yielded approximately 570,849 additional documented vaccinations that would have been needed at the respective assessments. The Gini coefficient for absolute deficits declined from 0.717 to 0.575 in the balanced panel, and the top-five jurisdiction share decreased from 53.4% to 38.2%. Thus, the increase in historical shortfalls was accompanied by a less concentrated distribution across the same jurisdictions.

In 2025–2026, Florida had the largest estimated absolute deficit, followed by Ohio, Georgia, Texas and Minnesota. These five jurisdictions accounted for 37.0% of the all-available-jurisdiction deficit. Idaho had the lowest documented coverage but ranked ninth by absolute deficit, illustrating the difference between the relative severity of a coverage gap and the number of vaccinations required to address it. Figure 3 illustrates the concentration of absolute deficits across all 49 eligible jurisdictions in 2025–2026.

**Figure 3.**
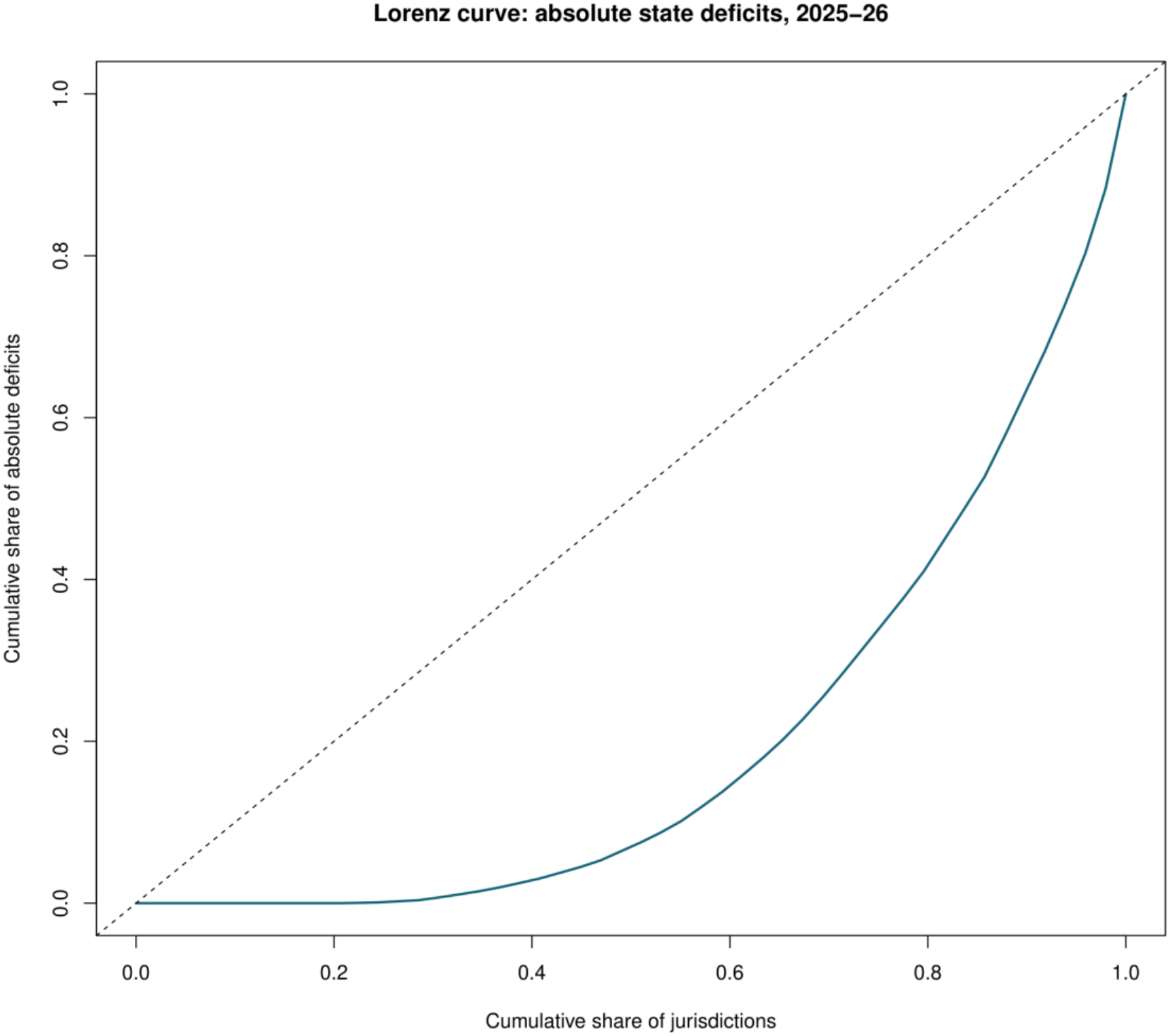
Lorenz curve of absolute jurisdiction-level MMR vaccination deficits, 2025–2026. The dashed diagonal represents equal distribution across jurisdictions. Gini coefficient = 0.597 (49 eligible jurisdictions). Absolute shortfalls reflect both enrollment and coverage.

### Gaps beyond documented exemptions

Among 49 jurisdictions with matched PAC and MMR denominators in 2024–2025, an estimated 153,792 of 285,636 children without up-to-date documented MMR coverage were represented by the PAC-based gap (53.8%). In 2025–2026, the corresponding estimates were 133,125 of 281,252 (47.3%). These findings indicate a sizeable opportunity to improve coverage beyond addressing reported exemptions, while acknowledging that exemption reporting definitions vary.

### Measles burden and exploratory ecological associations

The jurisdiction-level dataset contained 269 reported cases in 2024, 2,263 in 2025, and 6,021 through November 24, 2026. Spearman correlations between preceding kindergarten coverage and reported case rates were −0.061 (p=0.675), −0.454 (p<0.001), and −0.259 (p=0.072), respectively. Poisson dispersion statistics of 20.3, 168.1 and 415.7 indicated substantial overdispersion. The linked regression samples included 269, 2,227 and 6,011 cases in 2024, 2025 and 2026, respectively. In negative binomial models, each percentage-point reduction in prior coverage was associated with an IRR of 1.18 (95% CI, 1.01–1.38) in 2024, 1.11 (0.94–1.33) in 2025 and 1.16 (1.01–1.34) in 2026. The difference in significance across years is not evidence that the association itself changed; no formal between-year interaction was tested. Figure 4 illustrates the unadjusted relationship between preceding kindergarten coverage and 2026 reported case rates. Figure 5 presents the likelihood-based estimates and intervals.

**Figure 4.**
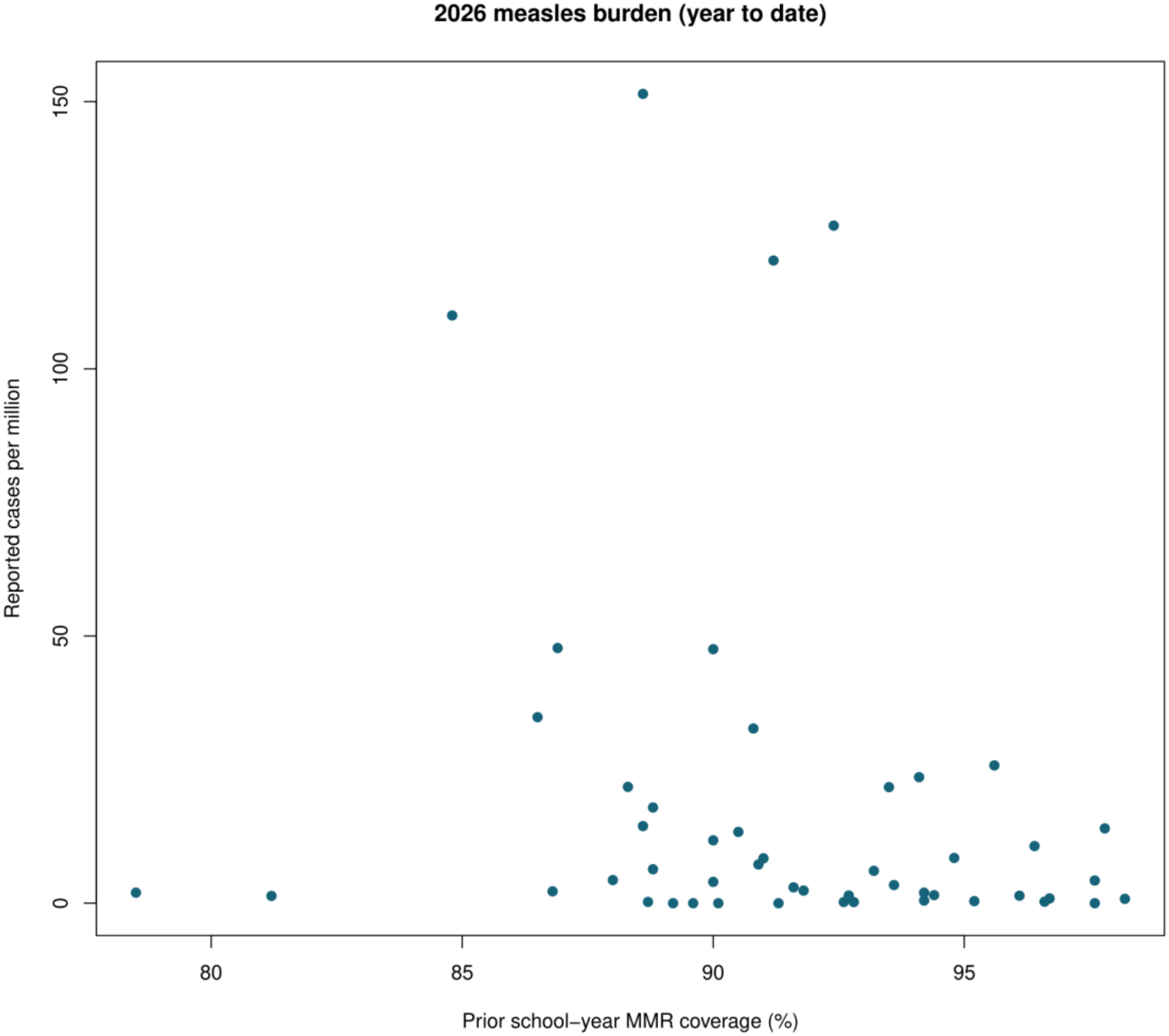
Preceding school-year kindergarten MMR coverage and reported measles cases per million residents, 2026 through November 24. Each point represents an eligible jurisdiction with linked data (n=49); the plot is descriptive and does not establish a causal relationship.

**Figure 5.**
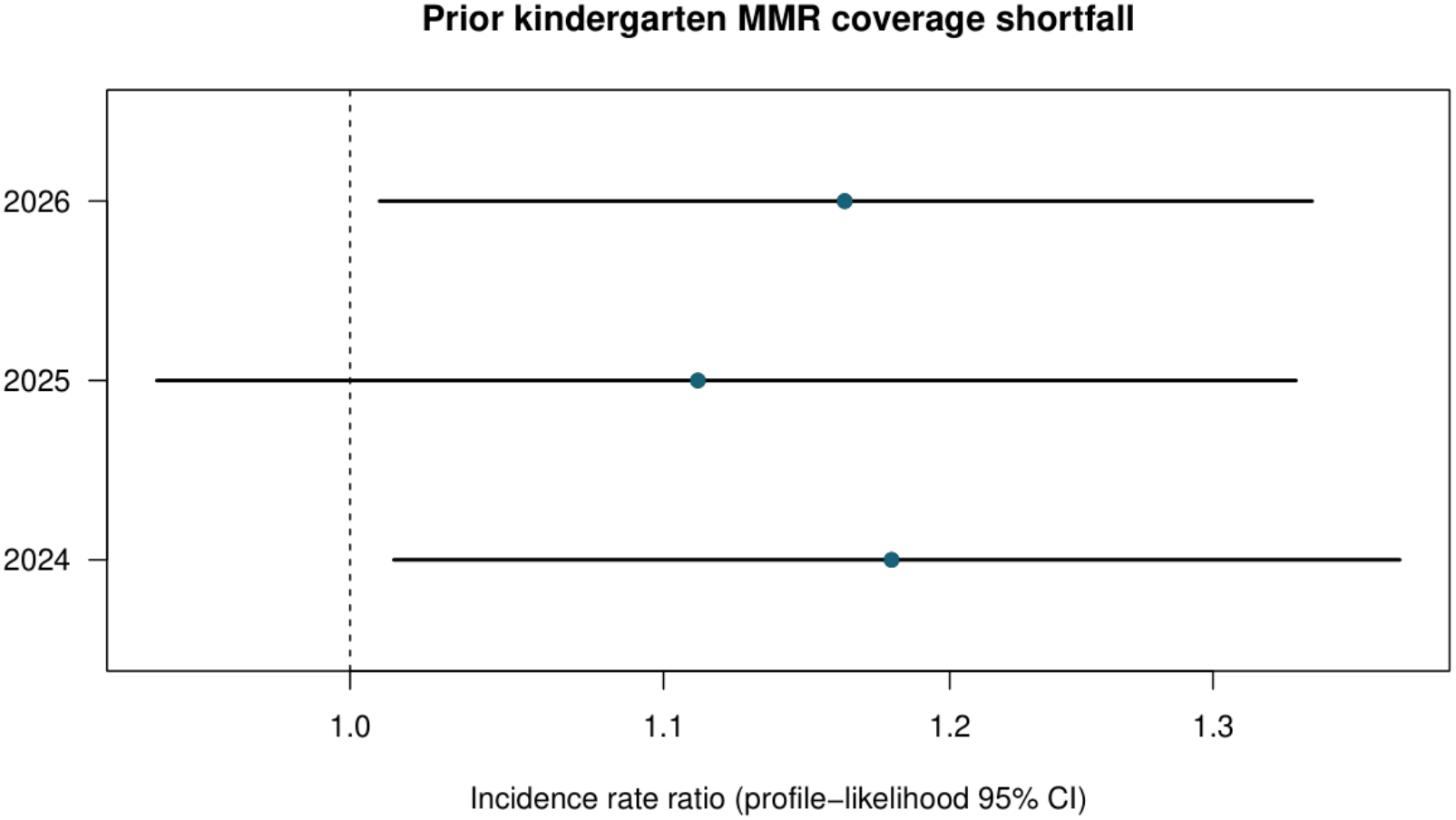
Year-specific negative binomial incidence rate ratios per percentage-point lower prior kindergarten MMR coverage, with 95% profile-likelihood confidence intervals. Models are exploratory and unadjusted; 2026 is a partial surveillance year.

In secondary 2026 analyses of 46 jurisdictions (5,670 cases), the mutually adjusted IRR for nonmedical exemptions was 1.272 (95% CI, 1.026–1.613; likelihood-ratio p=0.0283), whereas the PAC-based gap was not clearly associated with reported case rates (IRR, 1.078; 95% CI, 0.915–1.296; p=0.3742). Neither predictor was adjusted for other contextual confounders. The imprecise PAC estimate should not be interpreted as evidence that nonexempt undervaccination is harmless. Table 6 presents the corresponding sensitivity estimates.

**Table 1.** National coverage and jurisdiction-level shortfalls, 2019–2026.

| **School year** | **National coverage (%)** | **Below 95%, n/N** | **Enrollment** | **Deficit, n** | **Deficit /100** |
|---|---|---|---|---|---|
| 2019-20 | 95.2 | 28/48 | 4,015,193 | 34,262 | 0.85 |
| 2020-21 | 93.9 | 32/48 | 3,510,744 | 55,324 | 1.58 |
| 2021-22 | 93.0 | 36/50 | 3,835,130 | 94,270 | 2.46 |
| 2022-23 | 93.1 | 37/50 | 3,832,381 | 92,823 | 2.42 |
| 2023-24 | 92.7 | 39/50 | 3,823,506 | 106,152 | 2.78 |
| 2024-25 | 92.5 | 39/49 | 3,785,644 | 114,396 | 3.02 |
| 2025-26 | 92.4 | 39/49 | 3,692,432 | 111,512 | 3.02 |

National coverage is the published CDC estimate. Deficit estimates use the available jurisdictions for each year; counts are approximate because coverage is rounded.

**Table 2.**
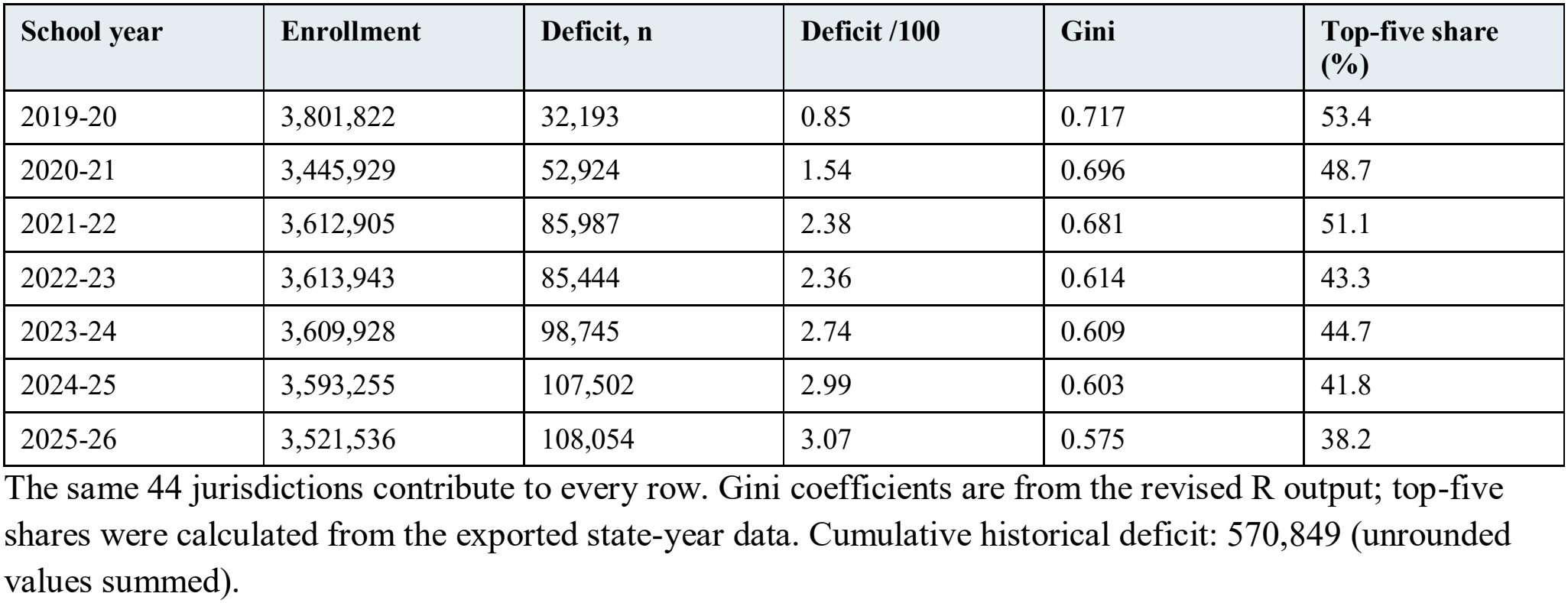
Balanced-panel vaccination deficits and concentration across 44 jurisdictions.

**Table 3.** Ten largest estimated state vaccination deficits, 2025–2026.

| **State** | **MMR (%)** | **Enrollment** | **Deficit, n** |
|---|---|---|---|
| Florida | 88.9 | 213,535 | 13,026 |
| Ohio | 88.1 | 129,087 | 8,907 |
| Georgia | 89.1 | 118,864 | 7,013 |
| Texas | 93.2 | 358,586 | 6,455 |
| Minnesota | 85.7 | 63,451 | 5,901 |
| Wisconsin | 85.1 | 59,360 | 5,877 |
| Arizona | 87.4 | 73,907 | 5,617 |
| Colorado | 87.7 | 60,049 | 4,384 |
| Idaho | 75.2 | 21,728 | 4,302 |
| Michigan | 90.9 | 104,614 | 4,289 |

Deficit is the estimated additional documented vaccinations needed for 95% coverage, not the number of currently susceptible children.

**Table 4.**
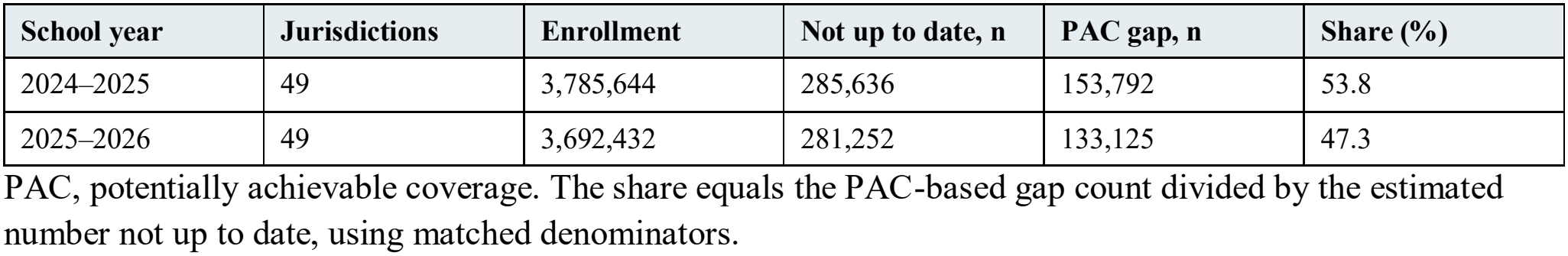
PAC-based gaps and incomplete documented MMR coverage.

| **School year** | **Jurisdictions** | **Enrollment** | **Not up to date, n** | **PAC gap, n** | **Share (%)** |
|---|---|---|---|---|---|
| 2024–2025 | 49 | 3,785,644 | 285,636 | 153,792 | 53.8 |
| 2025–2026 | 49 | 3,692,432 | 281,252 | 133,125 | 47.3 |

PAC, potentially achievable coverage. The share equals the PAC-based gap count divided by the estimated number not up to date, using matched denominators.

**Table 5.** Year-specific negative binomial models of reported measles cases.

| **Case year** | **Prior school year** | **N** | **Cases** | **IRR (95% CI)** | **p** |
|---|---|---|---|---|---|
| 2024 | 2022–23 | 50 | 269 | 1.179 (1.013–1.376) | 0.0339 |
| 2025 | 2023–24 | 50 | 2,227 | 1.112 (0.943–1.333) | 0.2145 |
| 2026 | 2024–25 | 49 | 6,011 | 1.162 (1.009–1.340) | 0.0376 |

Unadjusted ecological associations per percentage-point lower MMR coverage; population offset. Profile-likelihood confidence intervals and likelihood-ratio p-values. 2026 is a partial year.

**Table 6.** Mutually adjusted 2026 exemption and PAC-based gap models by missing-value assumption.

| **Scenario** | **N** | **Cases** | **Predictor** | **IRR (95% CI)** | **LRT p** |
|---|---|---|---|---|---|
| Reported values | 46 | 5,670 | Nonmedical exemptions | 1.272 (1.026–1.613) | 0.0283 |
| Reported values | 46 | 5,670 | PAC gap | 1.078 (0.915–1.296) | 0.3742 |
| CA, NY zero assumption | 48 | 6,005 | Nonmedical exemptions | 1.247 (1.032–1.520) | 0.0225 |
| CA, NY zero assumption | 48 | 6,005 | PAC gap | 1.065 (0.912–1.270) | 0.4325 |
| CA, ME, NY zero assumption | 49 | 6,011 | Nonmedical exemptions | 1.251 (1.044–1.513) | 0.0160 |
| CA, ME, NY zero assumption | 49 | 6,011 | PAC gap | 1.066 (0.917–1.267) | 0.4098 |

Each IRR is per percentage-point increase, mutually adjusted for the other listed predictor; population offset. Profile-likelihood CIs; likelihood-ratio tests. Zero assignments are sensitivity assumptions, not observed values.

### Sensitivity analyses and model diagnostics

Alternative benchmarks of 90% and 97% yielded 21,736 and 172,843 estimated vaccinations, respectively, compared with 111,512 at 95%. Restricting the latest cohort to jurisdictions surveying at least 90% or 95% of enrollment yielded standardized deficits of 2.99 and 2.92 per 100 kindergartners, respectively, versus 3.02 in the unrestricted analysis. In 2026, excluding the largest case-contributing state yielded an IRR of 1.180 (95% CI, 1.038–1.339), while excluding New York and Texas yielded 1.181 (1.009–1.389). Leave-one-jurisdiction-out 2026 IRRs ranged from 1.126 to 1.193; all exceeded one, but nine of 49 exclusions yielded likelihood-ratio p-values at or above 0.05. Nevertheless, the exported model residuals showed marked underprediction of cases in Pennsylvania (1,656 observed versus 191 fitted; Pearson residual 4.85) and South Carolina (670 versus 97; residual 3.71), indicating considerable unexplained heterogeneity. These results support cautious interpretation rather than a claim of reliable outbreak prediction. Exploratory Moran’s I was −0.112 (p=0.186), 0.187 (p=0.020), and −0.003 (p=0.819) in 2024, 2025 and 2026, respectively. The 2025 residual pattern suggests potential spatial dependence; these diagnostics do not establish spatial independence in other years.

## Discussion

Our analysis documents three related but distinct dimensions of U.S. measles prevention gaps during the period surrounding the loss of elimination status. First, the magnitude of benchmark-relative vaccination shortfalls increased substantially across successive kindergarten cohorts. Second, absolute deficits became less geographically concentrated within a fixed panel of jurisdictions, indicating that the rising shortfall was not restricted to a small group of states. Third, the PAC-based analysis identified a substantial component of incomplete documented coverage beyond reported exemptions. Together, these findings highlight the need to monitor the number and distribution of missing documented vaccinations, rather than relying exclusively on national coverage percentages.

The estimated historical deficit of approximately 571,000 vaccinations is a cumulative program-planning indicator, not the size of the susceptible population in 2026. Children may have received catch-up vaccination, moved between states, or lacked documentation despite previous vaccination. The annual CDC reports describe coverage changes [8, 10, 11]; our approach complements them by applying a consistent benchmark and aggregating enrollment-weighted shortfalls across comparable school-entry cohorts. The increase in standardized shortfalls indicates that changes in kindergarten enrollment alone do not explain the rising absolute deficit. Evidence of pandemic-era disruption to routine vaccination delivery [14] provides a plausible historical context, although this ecological analysis cannot identify the causes of the observed trend.

Geographic concentration adds a separate dimension to immunization planning. States with large kindergarten populations can account for substantial absolute deficits even when their percentage coverage is closer to the benchmark. Conversely, lower coverage in smaller states may indicate local vulnerability while requiring fewer vaccinations in absolute terms. The decline in the Gini coefficient among the same 44 jurisdictions denotes a less concentrated distribution of a growing deficit, not improved equity or lower outbreak risk. Previous simulation work showed that clustering of exemptions within schools can produce larger outbreaks than a geographically dispersed distribution [1]. In the initial West Texas outbreak response, county-level MMR coverage varied substantially around the statewide estimate [21]. These findings reinforce the need to distinguish state-level resource planning from the finer-scale identification of transmission-prone communities. Our Gini analysis concerns the distribution of absolute shortfalls, not spatial autocorrelation or individual-level inequity.

The PAC results support separating incomplete documented coverage from reported exemptions when planning interventions. In the latest cohort, the PAC-based gap represented 47.3% of estimated incomplete coverage. This indirect estimate does not identify why individual children were not up to date. Access barriers, delayed doses, provisional enrollment and missing records may contribute [10, 11]. Evidence from policy evaluation suggests that repeal of nonmedical exemptions is associated with improved kindergarten vaccination coverage [22], and state-level research documents the association between exemptions and MMR coverage [17]. Our results suggest that efforts focused solely on exemption policy may overlook other opportunities for improvement. Record reconciliation, reminder systems and accessible catch-up services are complementary strategies; PAC is not a forecast of actual uptake.

Lower prior kindergarten coverage was associated with higher reported measles incidence in the exploratory 2024 and 2026 models. These findings are directionally consistent with prior modeling research [18] and the recent state-level preprint [19], although differences in exposure timing, analytic samples, observation windows and covariate adjustment prevent direct comparisons of effect sizes. Our regression results are unadjusted for contextual confounders. The considerable residual underprediction in Pennsylvania and South Carolina illustrates the limitations of using one statewide coverage indicator to explain outbreak magnitude. Travel-associated spread [23], geographically localized susceptibility [1] and heterogeneous outbreak response [21] offer plausible explanations for residual variation. The imprecise PAC association in the mutually adjusted model does not demonstrate that nonexempt undervaccination is epidemiologically unimportant. The analyses support hypothesis generation, not causal inference or reliable prediction of outbreak size. The 2026 coverage association was sensitive to single-jurisdiction exclusions, and evidence for the nonmedical exemption association persisted under both missing-value assumptions. Positive estimates should be interpreted in light of the exploratory nature of the analyses, multiple comparisons and potential spatial dependence.

The loss of U.S. elimination status provides the public health context for this analysis. It was determined by evidence of continuous transmission, not by crossing a particular kindergarten coverage threshold [4]. Our data cannot identify the transmission chains responsible for the loss of status or quantify the contribution of specific jurisdictions to that decision. Rather, they document changes in prevention indicators during the years preceding and accompanying the resurgence. Restoration of elimination requires interruption of transmission, rapid case detection and outbreak response, and sustained high vaccination coverage; the deficit measures proposed here can complement, but not substitute for, these activities. Earlier outbreaks had also threatened U.S. elimination status [2].

### Public health implications

Routine surveillance dashboards could report both percentage coverage and estimated absolute shortfalls, alongside PAC and exemptions. Jurisdictions with large absolute shortfalls may require greater vaccination delivery capacity, while jurisdictions with large relative gaps may benefit from targeted investigation and outreach. School-level follow-up can help distinguish missing records from missed doses and identify opportunities for catch-up vaccination. Future analyses should link repeated coverage assessments with longitudinal vaccine registries, age-specific surveillance, and more granular geographic indicators to assess how much of the historical shortfall persists and how it relates to subsequent transmission. The utility of such targeted approaches is consistent with the community-engagement and vaccination recommendations described in recent outbreak reports [3, 21].

### Strengths and limitations

Strengths include the use of publicly accessible national surveillance sources, explicit enrollment denominators, a fixed seven-cohort panel, transparent benchmark calculations and multiple sensitivity analyses. The approach separates administrative coverage gaps from biological susceptibility and distinguishes national visitor-inclusive totals from state-reported case counts. The reproducible R workflow retained missing values and used consistent samples in all likelihood-ratio comparisons.

Several limitations are important. The ecological design prevents individual-level or causal inference. Kindergarten coverage measures one age cohort, whereas measles counts include all ages. Published coverage estimates are rounded and derived from heterogeneous assessment methods; extrapolation to enrollment totals introduces uncertainty that is not represented by the descriptive point estimates. Seven-cohort sums cannot account for later vaccination or migration. Missing jurisdictions can affect national reconstructions, and the balanced panel may not represent excluded jurisdictions. State-level measures mask within-state variation, and geographic comparisons of absolute deficits partly reflect population size. PAC and exemption measures may be based on all-vaccine rather than MMR-specific reporting, and the PAC-based gap is an indirect estimate. Surveillance counts may be revised and affected by case ascertainment. The partial 2026 period was not annualized, and 2025 population was used as a proxy denominator. The primary regression models were unadjusted, with substantial residual heterogeneity, evidence of residual spatial dependence in 2025 and sensitivity of 2026 inference to individual jurisdictions and multiple exploratory comparisons. The study does not measure transmission chains, vaccine effectiveness, or causal determinants of elimination loss. Because of differences in reporting practices, these results should be interpreted in conjunction with the CDC school-vaccination documentation and published corrections [11, 13].

## Conclusions

The decline in national kindergarten MMR coverage during 2019–2026 was accompanied by a marked increase in estimated benchmark-relative vaccination deficits across successive cohorts. The balanced-panel analysis suggests that these gaps became more geographically widespread, while PAC-based estimates indicate meaningful opportunities beyond reported exemptions. Monitoring absolute and relative shortfalls together may strengthen immunization planning in the context of measles resurgence. Future work should determine whether historical school-entry deficits persist after catch-up vaccination and evaluate their relationship with localized transmission using finer-scale data.

## Supporting information

Supplementary Material: R Analysis Code, Source Data, and Reproducibility Documentation

## Data Availability

All data used in this study are publicly available from the Centers for Disease Control and Prevention (CDC) SchoolVaxView, CDC Measles Cases and Outbreaks surveillance, and the United States Census Bureau.
The original datasets are available at:
https://data.cdc.gov/Vaccinations/Vaccination-Coverage-and-Exemptions-among-Kinderga/ijqb-a7ye
https://www.cdc.gov/measles/data-research/
https://www.census.gov/programs-surveys/popest.html
The principal analytical findings are presented in the manuscript, including its tables and figures.

https://data.cdc.gov/d/ijqb-a7ye

## Declarations

### Ethics and consent

This study used only publicly available aggregate surveillance and population data that were openly accessible before study initiation. No individual identifiers were accessed, no participants were recruited or contacted, and no primary data were collected. No formal institutional ethics determination has been documented; no IRB approval or exemption is claimed.

### Data availability

All source data were publicly accessible before study initiation: CDC SchoolVaxView (https://data.cdc.gov/d/ijqb-a7ye); CDC Measles Cases and Outbreaks (https://www.cdc.gov/measles/data-research/); and U.S. Census Bureau population estimates (https://www.census.gov/programs-surveys/popest.html). The CDC CSV snapshots were downloaded on 2 December 2026. The principal analytical findings are presented in the manuscript, including its tables and figures.

