## Supplementary Material: R Analysis Code, Source Data, and Reproducibility Documentation for "The Illusion of Protection: Accumulating Kindergarten MMR Vaccination Deficits Across U.S. States and the Loss of Measles Elimination, 2019-2026": Measles_Final_Reproducibility.R

```
# ================================================================
# THE ILLUSION OF PROTECTION
# Accumulating Kindergarten MMR Vaccination Deficits Across
# U.S. States and the Loss of Measles Elimination, 2019-2026
#
# Complete revised statistical analysis
# Software: R / RStudio
# ================================================================

rm(list = ls())

options(stringsAsFactors = FALSE, scipen = 999)

# ================================================================
# 1. REQUIRED PACKAGE
# ================================================================

if (!requireNamespace("MASS", quietly = TRUE)) {
  install.packages(
    "MASS",
    repos = "https://cloud.r-project.org"
  )
}

library(MASS)

# ================================================================
# 2. INPUT FILES AND WORKING DIRECTORY
# ================================================================

vfile <- paste0(
  "Vaccination_Coverage_and_Exemptions_",
  "among_Kindergartners_20261202.csv"
)

cfile <- "MeaslesCasesMap.csv"

if (!all(file.exists(c(vfile, cfile)))) {
  message("Select the original vaccination CSV file.")
  
  selected <- file.choose()
  
  setwd(dirname(selected))
  
  vfile <- basename(selected)
}

stopifnot(
  file.exists(vfile),
  file.exists(cfile)
)

out <- "Measles_Results_Final"

dir.create(out, showWarnings = FALSE)

export_csv <- function(x, name) {
  write.csv(
    x,
    file.path(out, paste0(name, ".csv")),
    row.names = FALSE,
    na = ""
  )
}

num <- function(x) {
  suppressWarnings(as.numeric(as.character(x)))
}

# ================================================================
# 3. MAIN ANALYSIS FUNCTION
# ================================================================

run_analysis <- function() {
  
  log_file <- file(
    file.path(out, "Analysis_Report.txt"),
    open = "wt"
  )
  
  sink(log_file, split = TRUE)
  
  on.exit({
    sink()
    close(log_file)
  }, add = TRUE)
  
  cat("=================================================\n")
  cat("MEASLES ECOLOGICAL ANALYSIS\n")
  cat("=================================================\n")
  cat("Run date:", as.character(Sys.Date()), "\n\n")
  
  print(tools::md5sum(c(vfile, cfile)))
  
  # ==============================================================
  # 4. IMPORT ORIGINAL DATA
  # ==============================================================
  
  v <- read.csv(
    vfile,
    check.names = FALSE,
    na.strings = c("", "NA", "NR"),
    fileEncoding = "UTF-8-BOM"
  )
  
  cases <- read.csv(
    cfile,
    check.names = FALSE,
    na.strings = c("", "NA"),
    fileEncoding = "UTF-8-BOM"
  )
  
  cat("\nORIGINAL DATA DIMENSIONS\n")
  
  print(dim(v))
  print(dim(cases))
  
  print(names(v))
  print(names(cases))
  
  print(colSums(is.na(v)))
  print(colSums(is.na(cases)))
  
  required_v <- c(
    "Vaccine/Exemption",
    "Dose",
    "Geography Type",
    "Geography",
    "School Year",
    "Estimate (%)",
    "Population Size",
    "Percent Surveyed",
    "Footnotes",
    "Survey Type"
  )
  
  stopifnot(all(required_v %in% names(v)))
  
  stopifnot(
    all(c(
      "Location", "2024", "2025", "2026"
    ) %in% names(cases))
  )
  
  states <- c(state.name, "District of Columbia")
  
  # ==============================================================
  # 5. EXTRACT MMR VACCINATION DATA
  # ==============================================================
  
  raw_mmr <- v[
    which(v[["Vaccine/Exemption"]] == "MMR"),
  ]
  
  m <- data.frame(
    state = trimws(raw_mmr[["Geography"]]),
    school_year = raw_mmr[["School Year"]],
    coverage = num(raw_mmr[["Estimate (%)"]]),
    kindergarten_n = num(raw_mmr[["Population Size"]]),
    percent_surveyed = num(raw_mmr[["Percent Surveyed"]]),
    footnotes = raw_mmr[["Footnotes"]],
    survey_type = raw_mmr[["Survey Type"]]
  )
  
  stopifnot(
    !anyDuplicated(m[c("state", "school_year")])
  )
  
  stopifnot(
    all(
      is.na(m$coverage) |
        (m$coverage >= 0 & m$coverage <= 100)
    )
  )
  
  stopifnot(
    all(
      is.na(m$kindergarten_n) |
        m$kindergarten_n > 0
    )
  )
  
  # ==============================================================
  # 6. PAC AND EXEMPTION INDICATORS
  # ==============================================================
  
  get_indicator <- function(vaccine, dose = NULL, label) {
    
    keep <- v[["Vaccine/Exemption"]] == vaccine
    
    if (!is.null(dose)) {
      keep <- keep &
        !is.na(v$Dose) &
        v$Dose == dose
    }
    
    a <- v[which(keep), ]
    
    z <- data.frame(
      state = trimws(a$Geography),
      school_year = a[["School Year"]],
      estimate = num(a[["Estimate (%)"]]),
      indicator_n = num(a[["Population Size"]])
    )
    
    stopifnot(
      !anyDuplicated(z[c("state", "school_year")])
    )
    
    names(z)[3:4] <- c(
      label,
      paste0(label, "_n")
    )
    
    z
  }
  
  indicators <- list(
    c("MMR (PAC)", "", "pac"),
    c("Exemption", "Non-Medical Exemption", "nme"),
    c("Exemption", "Medical Exemption", "me"),
    c("Exemption", "Any Exemption", "anyex")
  )
  
  for (spec in indicators) {
    
    dose <- if (spec[2] == "") NULL else spec[2]
    
    m <- merge(
      m,
      get_indicator(spec[1], dose, spec[3]),
      by = c("state", "school_year"),
      all.x = TRUE,
      sort = FALSE
    )
  }
  
  # Preserve reported missing exemption values.
  # Zero assumptions are examined in sensitivity analyses.
  
  m$hidden_gap_raw <- m$pac - m$coverage
  
  m$hidden_gap <- ifelse(
    !is.na(m$hidden_gap_raw) &
      m$hidden_gap_raw >= 0 &
      m$pac <= 100 &
      m$pac_n == m$kindergarten_n,
    m$hidden_gap_raw,
    NA_real_
  )
  
  export_csv(m, "QC_all_MMR_records")
  
  # ==============================================================
  # 7. CREATE STATE-YEAR ANALYTICAL DATASET
  # ==============================================================
  
  years <- sort(unique(m$school_year))
  
  grid <- expand.grid(
    state = states,
    school_year = years,
    stringsAsFactors = FALSE
  )
  
  s <- merge(
    grid,
    m[m$state %in% states, ],
    by = c("state", "school_year"),
    all.x = TRUE,
    sort = FALSE
  )
  
  s$end_year <- as.integer(
    substr(s$school_year, 1, 4)
  ) + 1L
  
  s$valid <- !is.na(s$coverage) &
    !is.na(s$kindergarten_n)
  
  s$below95 <- ifelse(
    is.na(s$coverage),
    NA,
    s$coverage < 95
  )
  
  # Positive shortfall for descriptive burden estimates.
  
  s$gap_pp <- pmax(0, 95 - s$coverage)
  
  # Signed shortfall for regression.
  # Preserves coverage differences above the benchmark.
  
  s$signed_gap_pp <- 95 - s$coverage
  
  s$deficit <- s$kindergarten_n *
    s$gap_pp / 100
  
  s$without_documented_coverage <-
    s$kindergarten_n *
    (100 - s$coverage) / 100
  
  s$hidden_gap_count <- s$kindergarten_n *
    s$hidden_gap / 100
  
  s$region <- as.character(
    state.region[match(s$state, state.name)]
  )
  
  s$region[s$state == "District of Columbia"] <- "South"
  
  export_csv(s, "01_state_year_clean")
  
  export_csv(
    s[!s$valid, ],
    "QC_missing_state_years"
  )
  
  # ==============================================================
  # 8. GINI COEFFICIENT
  # ==============================================================
  
  gini <- function(x) {
    
    x <- sort(x[is.finite(x)])
    
    n <- length(x)
    
    if (n < 2 || sum(x) <= 0) {
      return(NA_real_)
    }
    
    2 * sum(seq_len(n) * x) /
      (n * sum(x)) -
      (n + 1) / n
  }
  
  # ==============================================================
  # 9. HISTORICAL ANNUAL SUMMARY
  # ==============================================================
  
  annual <- do.call(
    rbind,
    lapply(split(s, s$school_year), function(d) {
      
      z <- d[d$valid, ]
      
      nc <- sum(!is.na(d$coverage))
      
      x <- z$deficit
      
      data.frame(
        school_year = d$school_year[1],
        valid_coverage = nc,
        valid_denominator = nrow(z),
        below95 = sum(d$below95, na.rm = TRUE),
        
        pct_below95 = if (nc > 0)
          100 * sum(d$below95, na.rm = TRUE) / nc
        else NA_real_,
        
        min_coverage = if (nc > 0)
          min(d$coverage, na.rm = TRUE)
        else NA_real_,
        
        max_coverage = if (nc > 0)
          max(d$coverage, na.rm = TRUE)
        else NA_real_,
        
        mean_state_coverage = if (nc > 0)
          mean(d$coverage, na.rm = TRUE)
        else NA_real_,
        
        kindergarten_n = sum(z$kindergarten_n),
        
        weighted_coverage = if (nrow(z) > 0)
          weighted.mean(z$coverage, z$kindergarten_n)
        else NA_real_,
        
        total_deficit = if (nrow(z) > 0)
          sum(x)
        else NA_real_,
        
        deficit_per_100 = if (nrow(z) > 0)
          100 * sum(x) / sum(z$kindergarten_n)
        else NA_real_,
        
        gini_absolute_deficits = gini(x),
        
        gini_gap_pp = gini(z$gap_pp),
        
        top5_share = if (sum(x) > 0)
          100 * sum(
            head(sort(x, decreasing = TRUE), 5)
          ) / sum(x)
        else NA_real_
      )
    })
  )
  
  nat <- m[
    m$state == "United States",
    c("school_year", "coverage", "kindergarten_n")
  ]
  
  names(nat)[2:3] <- c(
    "official_national_coverage",
    "official_national_n"
  )
  
  annual <- merge(
    annual,
    nat,
    by = "school_year",
    all.x = TRUE
  )
  
  annual <- annual[order(annual$school_year), ]
  
  export_csv(annual, "02_annual_summary")
  
  cat("\nANNUAL VACCINATION SUMMARY\n")
  
  print(annual)
  
  # ==============================================================
  # 10. LATEST STATE-LEVEL DEFICITS
  # ==============================================================
  
  latest <- s[s$school_year == "2025-26", ]
  
  latest <- latest[
    order(-latest$deficit, na.last = TRUE),
  ]
  
  export_csv(
    latest,
    "03_latest_state_deficits"
  )
  
  cat("\nLATEST STATE DEFICITS\n")
  
  print(
    latest[, c(
      "state",
      "coverage",
      "kindergarten_n",
      "gap_pp",
      "deficit"
    )],
    row.names = FALSE
  )
  
  # ==============================================================
  # 11. POTENTIALLY ACHIEVABLE COVERAGE
  # ==============================================================
  
  pac_summary <- do.call(
    rbind,
    lapply(split(s, s$school_year), function(d) {
      
      z <- d[
        d$valid & !is.na(d$hidden_gap),
      ]
      
      den <- sum(z$without_documented_coverage)
      
      data.frame(
        school_year = d$school_year[1],
        n = nrow(z),
        enrollment = sum(z$kindergarten_n),
        
        hidden_gap_count = if (nrow(z) > 0)
          sum(z$hidden_gap_count)
        else NA_real_,
        
        not_up_to_date_count = if (nrow(z) > 0)
          den
        else NA_real_,
        
        estimated_nonexempt_share = if (den > 0)
          100 * sum(z$hidden_gap_count) / den
        else NA_real_
      )
    })
  )
  
  export_csv(
    pac_summary,
    "13_PAC_gap_summary"
  )
  
  export_csv(
    s[
      !is.na(s$hidden_gap_raw) &
        is.na(s$hidden_gap),
    ],
    "QC_PAC_inconsistent_records"
  )
  
  cat("\nPAC-BASED VACCINATION GAPS\n")
  
  print(pac_summary)
  
  # ==============================================================
  # 12. ACCUMULATED COHORT DEFICITS
  # ==============================================================
  
  post <- s[
    s$end_year >= 2020 &
      s$end_year <= 2026,
  ]
  
  complete_states <- names(
    which(
      tapply(post$valid, post$state, sum) == 7
    )
  )
  
  bal <- post[
    post$state %in% complete_states,
  ]
  
  cat(
    "\nComplete seven-cohort jurisdictions:",
    length(complete_states),
    "\n"
  )
  
  cohort <- do.call(
    rbind,
    lapply(split(post, post$state), function(d) {
      
      z <- d[d$valid, ]
      
      n <- nrow(z)
      
      data.frame(
        state = d$state[1],
        observed_cohorts = n,
        
        sum_observed_cohort_deficits = if (n > 0)
          sum(z$deficit)
        else NA_real_,
        
        sum_observed_enrollment = if (n > 0)
          sum(z$kindergarten_n)
        else NA_real_,
        
        complete_7_cohorts = n == 7
      )
    })
  )
  
  export_csv(
    cohort,
    "04_accumulated_cohort_deficits"
  )
  
  export_csv(
    cohort[cohort$complete_7_cohorts, ],
    "05_balanced_cohort_deficits"
  )
  
  cat(
    "\nBalanced cumulative deficit:",
    sum(bal$deficit),
    "\n"
  )
  
  # ==============================================================
  # 13. BALANCED-PANEL ANNUAL ANALYSIS
  # ==============================================================
  
  ba <- aggregate(
    cbind(deficit, kindergarten_n) ~ school_year,
    data = bal,
    FUN = sum
  )
  
  ba <- ba[order(ba$school_year), ]
  
  ba$deficit_per100 <- 100 *
    ba$deficit / ba$kindergarten_n
  
  ba$gini_absolute_deficits <- vapply(
    ba$school_year,
    function(y) {
      gini(bal$deficit[bal$school_year == y])
    },
    numeric(1)
  )
  
  ba$gini_gap_pp <- vapply(
    ba$school_year,
    function(y) {
      gini(bal$gap_pp[bal$school_year == y])
    },
    numeric(1)
  )
  
  ba$top5_share <- vapply(ba$school_year, function(y) {
    x <- bal$deficit[bal$school_year == y]
    if (sum(x) > 0) 100 * sum(head(sort(x, decreasing=TRUE), 5))/sum(x) else NA_real_
  }, numeric(1))

  export_csv(
    ba,
    "14_balanced_annual_summary"
  )
  
  cat("\nBALANCED ANNUAL SUMMARY\n")
  
  print(ba)
  
  first_deficit <- ba$deficit[1]
  
  last_deficit <- tail(ba$deficit, 1)
  
  cat(
    "\nPercentage increase in balanced annual deficits:",
    100 * (last_deficit - first_deficit) /
      first_deficit,
    "\n"
  )
  
  # ==============================================================
  # 14. COVERAGE BENCHMARK SENSITIVITY
  # ==============================================================
  
  threshold_sensitivity <- do.call(
    rbind,
    lapply(c(90, 95, 97), function(t) {
      
      z <- latest[latest$valid, ]
      
      data.frame(
        benchmark = t,
        n = nrow(z),
        below = sum(z$coverage < t),
        
        deficit = sum(
          z$kindergarten_n *
            pmax(0, t - z$coverage) / 100
        )
      )
    })
  )
  
  export_csv(
    threshold_sensitivity,
    "06_threshold_sensitivity"
  )
  
  print(threshold_sensitivity)
  
  survey_sensitivity <- do.call(
    rbind,
    lapply(c(0, 80, 90, 95), function(t) {
      
      z <- latest[
        latest$valid &
          !is.na(latest$percent_surveyed) &
          latest$percent_surveyed >= t,
      ]
      
      data.frame(
        min_percent_surveyed = t,
        n = nrow(z),
        deficit = sum(z$deficit),
        
        deficit_per100 = if (nrow(z) > 0)
          100 * sum(z$deficit) /
          sum(z$kindergarten_n)
        else NA_real_
      )
    })
  )
  
  export_csv(
    survey_sensitivity,
    "07_survey_coverage_sensitivity"
  )
  
  # ==============================================================
  # 15. CLEAN MEASLES CASE DATA
  # ==============================================================
  
  stopifnot(!anyDuplicated(cases$Location))
  
  stopifnot(
    all(
      cases$Location %in%
        c(states, "New York City")
    )
  )
  
  # New York and NYC are combined under the assumption
  # that they are mutually exclusive reporting jurisdictions.
  # Verify against source documentation before publication.
  
  case_long <- do.call(
    rbind,
    lapply(2024:2026, function(y) {
      
      data.frame(
        state = ifelse(
          cases$Location == "New York City",
          "New York",
          cases$Location
        ),
        
        year = y,
        
        cases = num(
          cases[[as.character(y)]]
        )
      )
    })
  )
  
  stopifnot(
    all(is.finite(case_long$cases)),
    all(case_long$cases >= 0),
    all(case_long$cases == floor(case_long$cases))
  )
  
  case_state <- aggregate(
    cases ~ state + year,
    data = case_long,
    FUN = sum
  )
  
  stopifnot(nrow(case_state) == 153)
  
  export_csv(
    case_state,
    "08_measles_state_cases"
  )
  
  cat("\nMEASLES CASE TOTALS\n")
  
  print(
    aggregate(
      cases ~ year,
      data = case_state,
      FUN = sum
    )
  )
  
  # ==============================================================
  # 16. MERGE VACCINATION AND MEASLES DATA
  # ==============================================================
  
  # Exposure: school year ending before the case calendar year.
  # 2023-24 coverage -> 2025 measles cases
  # 2024-25 coverage -> 2026 measles cases
  
  lagged <- s
  
  lagged$year <- lagged$end_year + 1L
  
  joined <- merge(
    case_state,
    lagged,
    by = c("state", "year"),
    all.x = TRUE
  )
  
  stopifnot(
    !anyDuplicated(joined[c("state", "year")])
  )
  
  contemporary <- s
  
  contemporary$year <- contemporary$end_year
  
  export_csv(
    merge(
      case_state,
      contemporary,
      by = c("state", "year"),
      all.x = TRUE
    ),
    "09_contemporaneous_descriptive_only"
  )
  
  # ==============================================================
  # 17. CENSUS POPULATION DENOMINATORS
  # ==============================================================
  
  pfile <- "NST-EST2025-POPCHG2020-2025.csv"
  
  census_url <- paste0(
    "https://www2.census.gov/programs-surveys/",
    "popest/datasets/2020-2025/state/totals/",
    pfile
  )
  
  frozen_pop <- "Population_denominators_from_original_analysis.csv"
  if (!file.exists(pfile) && !file.exists(frozen_pop)) {
    
    tryCatch(
      download.file(
        census_url,
        pfile,
        mode = "wb",
        quiet = TRUE
      ),
      
      error = function(e) {
        message(
          "Automatic Census download failed: ",
          conditionMessage(e)
        )
      }
    )
  }
  
  pp <- tryCatch(
    read.csv(
      if (file.exists(frozen_pop)) frozen_pop else pfile,
      check.names = FALSE,
      fileEncoding = "latin1"
    ),
    
    error = function(e) NULL
  )
  
  cat("\nPopulation input checksum:\n")
  print(tools::md5sum(if (file.exists(frozen_pop)) frozen_pop else pfile))
  joined$population <- NA_real_
  
  if (
    !is.null(pp) &&
    all(c(
      "NAME",
      "POPESTIMATE2024",
      "POPESTIMATE2025"
    ) %in% names(pp))
  ) {
    
    pp <- pp[pp$NAME %in% states, ]
    
    stopifnot(!anyDuplicated(pp$NAME))
    
    for (y in 2024:2026) {
      
      i <- joined$year == y
      
      pop_column <- paste0(
        "POPESTIMATE",
        min(y, 2025)
      )
      
      joined$population[i] <- num(
        pp[[pop_column]][
          match(joined$state[i], pp$NAME)
        ]
      )
    }
  }
  
  # Optional fallback if a validated pop2025.csv exists.
  
  if (file.exists("pop2025.csv")) {
    
    alt <- read.csv("pop2025.csv")
    
    if (
      all(c(
        "State", "Pop2025"
      ) %in% names(alt)) &&
      !anyDuplicated(alt$State)
    ) {
      
      ix <- is.na(joined$population) &
        joined$year >= 2025
      
      joined$population[ix] <- num(
        alt$Pop2025[
          match(joined$state[ix], alt$State)
        ]
      )
    }
  }
  
  joined$population_year <- pmin(
    joined$year,
    2025
  )
  
  joined$cases_per_million <- ifelse(
    is.finite(joined$population) &
      joined$population > 0,
    
    1000000 * joined$cases /
      joined$population,
    
    NA_real_
  )
  
  export_csv(
    joined,
    "10_lagged_analysis_dataset"
  )
  
  if (
    any(
      !is.finite(joined$population) |
      joined$population <= 0
    )
  ) {
    
    stop(
      paste(
        "Population denominators are missing.",
        "Download the official Census CSV",
        "into the research folder and rerun."
      )
    )
  }
  
  # ==============================================================
  # 18. NEGATIVE BINOMIAL FITTING FUNCTION
  # ==============================================================
  
  fit_nb <- function(f, d) {
    
    model <- tryCatch(
      
      MASS::glm.nb(
        f,
        data = d,
        control = glm.control(maxit = 200)
      ),
      
      error = function(e) {
        
        cat(
          "\nModel fitting failure:",
          conditionMessage(e),
          "\n"
        )
        
        NULL
      }
    )
    
    if (
      is.null(model) ||
      !isTRUE(model$converged) ||
      !is.null(model$th.warn) ||
      !is.finite(model$theta) ||
      model$theta <= 0
    ) {
      return(NULL)
    }
    
    model
  }
  
  # ==============================================================
  # 19. LIKELIHOOD-BASED INFERENCE
  # ==============================================================
  
  fit_model <- function(
    d,
    vars,
    y,
    label,
    profile = TRUE
  ) {
    
    needed <- c(
      "cases",
      "population",
      vars
    )
    
    # Same complete-case sample for full and reduced models.
    
    d <- d[
      complete.cases(d[, needed, drop = FALSE]) &
        is.finite(d$population) &
        d$population > 0,
      ,
      drop = FALSE
    ]
    
    if (
      nrow(d) < 20 ||
      sum(d$cases) == 0 ||
      any(
        vapply(
          d[vars],
          function(x) length(unique(x)) < 2,
          logical(1)
        )
      )
    ) {
      return(NULL)
    }
    
    formula_full <- reformulate(
      c(
        vars,
        "offset(log(population))"
      ),
      response = "cases"
    )
    
    model <- fit_nb(formula_full, d)
    
    if (is.null(model)) {
      return(NULL)
    }
    
    ll <- as.numeric(logLik(model))
    
    coefficient_table <- coef(summary(model))
    
    result <- lapply(vars, function(term) {
      
      formula_reduced <- reformulate(
        c(
          setdiff(vars, term),
          "offset(log(population))"
        ),
        response = "cases"
      )
      
      reduced_model <- fit_nb(
        formula_reduced,
        d
      )
      
      lr <- if (
        is.null(reduced_model) ||
        nobs(reduced_model) != nobs(model)
      ) {
        
        NA_real_
        
      } else {
        
        2 * (
          ll -
            as.numeric(logLik(reduced_model))
        )
      }
      
      lrt_p <- if (
        is.finite(lr) &&
        lr >= -0.000001
      ) {
        
        pchisq(
          max(0, lr),
          df = 1,
          lower.tail = FALSE
        )
        
      } else {
        
        NA_real_
      }
      
      beta <- unname(coef(model)[term])
      
      se <- coefficient_table[term, 2]
      
      # Profile likelihood:
      # fix the coefficient at a proposed value and
      # refit remaining coefficients and dispersion.
      
      objective <- function(a) {
        
        dd <- d
        
        dd$fixed_offset <- log(dd$population) +
          a * dd[[term]]
        
        fixed_formula <- reformulate(
          c(
            setdiff(vars, term),
            "offset(fixed_offset)"
          ),
          response = "cases"
        )
        
        fixed_model <- fit_nb(
          fixed_formula,
          dd
        )
        
        if (is.null(fixed_model)) {
          return(NA_real_)
        }
        
        2 * (
          ll -
            as.numeric(logLik(fixed_model))
        ) - qchisq(0.95, df = 1)
      }
      
      bound <- function(direction) {
        
        if (!profile) {
          return(NA_real_)
        }
        
        if (
          !is.finite(beta) ||
          !is.finite(se)
        ) {
          return(NA_real_)
        }
        
        step <- max(se, 0.01)
        
        for (i in seq_len(16)) {
          
          a <- beta + direction * step
          
          value <- objective(a)
          
          if (!is.finite(value)) {
            return(NA_real_)
          }
          
          if (value >= 0) {
            
            return(
              
              tryCatch(
                
                uniroot(
                  objective,
                  interval = sort(c(beta, a)),
                  tol = 0.0000001
                )$root,
                
                error = function(e) NA_real_
              )
            )
          }
          
          step <- step * 1.6
        }
        
        NA_real_
      }
      
      ci <- c(
        bound(-1),
        bound(1)
      )
      
      data.frame(
        year = y,
        model = label,
        term = term,
        n = nrow(d),
        cases = sum(d$cases),
        IRR = exp(beta),
        lower95 = exp(ci[1]),
        upper95 = exp(ci[2]),
        LRT_p = lrt_p,
        Wald_p_audit_only = coefficient_table[term, 4],
        theta = model$theta,
        
        CI_method = if (!profile) {
          
          "Not requested"
          
        } else if (all(is.finite(ci))) {
          
          "Profile likelihood; theta refitted"
          
        } else {
          
          "Profile failed"
        }
      )
    })
    
    result <- do.call(rbind, result)
    
    poisson_model <- glm(
      formula_full,
      data = d,
      family = poisson()
    )
    
    result$poisson_dispersion <- sum(
      residuals(
        poisson_model,
        type = "pearson"
      )^2
    ) / df.residual(poisson_model)
    
    result$NB_pearson_dispersion <- sum(
      residuals(
        model,
        type = "pearson"
      )^2
    ) / df.residual(model)
    
    result$AIC <- AIC(model)
    
    result$logLik <- ll
    
    cook <- tryCatch(
      cooks.distance(model),
      
      error = function(e) {
        rep(NA_real_, nrow(d))
      }
    )
    
    diagnostics <- data.frame(
      year = y,
      model = label,
      state = d$state,
      observed = d$cases,
      fitted = fitted(model),
      
      pearson = residuals(
        model,
        type = "pearson"
      ),
      
      deviance = residuals(
        model,
        type = "deviance"
      ),
      
      cooks_distance = as.numeric(cook)
    )
    
    list(
      results = result,
      diagnostics = diagnostics,
      states = d$state
    )
  }
  
  # ==============================================================
  # 20. PRIMARY YEAR-SPECIFIC REGRESSION MODELS
  # ==============================================================
  
  results <- list()
  
  diagnostics <- list()
  
  samples <- list()
  
  correlations <- list()
  
  influence <- list()
  
  for (y in 2024:2026) {
    
    d <- joined[
      joined$year == y &
        is.finite(joined$population) &
        joined$population > 0 &
        !is.na(joined$coverage) &
        !is.na(joined$cases),
    ]
    
    if (nrow(d) < 20 || sum(d$cases) == 0) {
      next
    }
    
    # Spearman correlation.
    
    if (
      length(unique(d$cases_per_million)) > 1 &&
      length(unique(d$coverage)) > 1
    ) {
      
      ct <- cor.test(
        d$coverage,
        d$cases_per_million,
        method = "spearman",
        exact = FALSE
      )
      
      correlations[[as.character(y)]] <- data.frame(
        year = y,
        n = nrow(d),
        rho = unname(ct$estimate),
        p = ct$p.value
      )
    }
    
    specifications <- c(
      "all",
      "exclude_largest_case_state",
      "exclude_NY_TX"
    )
    
    for (spec in specifications) {
      
      dd <- d
      
      if (spec == "exclude_largest_case_state") {
        
        dd <- d[-which.max(d$cases), ]
      }
      
      if (spec == "exclude_NY_TX") {
        
        dd <- d[
          !d$state %in% c("New York", "Texas"),
        ]
      }
      
      a <- fit_model(
        dd,
        "signed_gap_pp",
        y,
        spec
      )
      
      if (!is.null(a)) {
        
        key <- paste(y, spec)
        
        results[[key]] <- a$results
        
        diagnostics[[key]] <- a$diagnostics
        
        samples[[key]] <- data.frame(
          year = y,
          model = spec,
          state = a$states
        )
      }
    }
    
    # Corrected leave-one-state-out analysis:
    # only jurisdictions in the eligible analytical sample.
    
    for (st in unique(d$state)) {
      
      a <- fit_model(
        
        d[d$state != st, ],
        
        "signed_gap_pp",
        
        y,
        
        paste("exclude", st),
        
        profile = FALSE
      )
      
      if (!is.null(a)) {
        
        influence[[paste(y, st)]] <- a$results
      }
    }
  }
  
  stopifnot(length(results) > 0)
  
  r <- do.call(rbind, results)
  
  diag_main <- do.call(rbind, diagnostics)
  
  export_csv(
    r,
    "11_exploratory_negative_binomial"
  )
  
  export_csv(
    diag_main,
    "QC_model_residuals"
  )
  
  export_csv(
    do.call(rbind, samples),
    "QC_main_model_samples"
  )
  
  if (length(correlations) > 0) {
    
    export_csv(
      do.call(rbind, correlations),
      "12_exploratory_spearman"
    )
  }
  
  if (length(influence) > 0) {
    
    export_csv(
      do.call(rbind, influence),
      "16_leave_one_state_out"
    )
  }
  
  cat("\nPRIMARY LIKELIHOOD-BASED MODELS\n")
  
  print(r)
  
  # ==============================================================
  # 21. AUDIT NONMEDICAL EXEMPTION VALUES
  # ==============================================================
  
  disputed_states <- c(
    "California",
    "Maine",
    "New York",
    "Connecticut"
  )
  
  audit <- joined[
    joined$year %in% 2025:2026 &
      joined$state %in% disputed_states,
    
    c(
      "year",
      "school_year",
      "state",
      "nme",
      "coverage",
      "hidden_gap",
      "footnotes"
    )
  ]
  
  export_csv(
    audit,
    "QC_exemption_values"
  )
  
  cat("\nEXEMPTION AUDIT\n")
  
  print(audit)
  
  # ==============================================================
  # 22. EXEMPTION AND HIDDEN-GAP MODELS
  # ==============================================================
  
  secondary <- list()
  
  secondary_diag <- list()
  
  secondary_samples <- list()
  
  scenarios <- c(
    "reported_complete_case",
    "zero_CA_NY_assumption",
    "zero_CA_ME_NY_assumption"
  )
  
  for (y in 2025:2026) {
    
    d <- joined[joined$year == y, ]
    
    for (scenario in scenarios) {
      
      dd <- d
      
      assumed_zero <- switch(
        
        scenario,
        
        reported_complete_case =
          character(),
        
        zero_CA_NY_assumption =
          c("California", "New York"),
        
        zero_CA_ME_NY_assumption =
          c("California", "Maine", "New York")
      )
      
      # Never overwrite an observed nonzero value.
      # These are assumptions, not confirmed measured zeros.
      
      dd$nme[
        is.na(dd$nme) &
          dd$state %in% assumed_zero
      ] <- 0
      
      # Same analytical sample for all three model
      # specifications within each scenario.
      
      dd <- dd[
        complete.cases(
          dd[, c(
            "nme",
            "hidden_gap",
            "population",
            "cases"
          )]
        ) &
          dd$population > 0,
      ]
      
      model_variables <- list(
        "nme",
        "hidden_gap",
        c("nme", "hidden_gap")
      )
      
      for (vars in model_variables) {
        
        label <- paste(
          scenario,
          paste(vars, collapse = "+"),
          sep = ": "
        )
        
        a <- fit_model(
          dd,
          vars,
          y,
          label
        )
        
        if (!is.null(a)) {
          
          key <- paste(y, label)
          
          secondary[[key]] <- a$results
          
          secondary_diag[[key]] <- a$diagnostics
          
          secondary_samples[[key]] <- data.frame(
            year = y,
            model = label,
            state = a$states
          )
        }
      }
    }
  }
  
  if (length(secondary) > 0) {
    
    r2 <- do.call(rbind, secondary)
    
    export_csv(
      r2,
      "15_PAC_exemption_models"
    )
    
    export_csv(
      do.call(rbind, secondary_diag),
      "QC_secondary_residuals"
    )
    
    export_csv(
      do.call(rbind, secondary_samples),
      "QC_secondary_model_samples"
    )
    
    cat("\nSECONDARY EXEMPTION MODELS\n")
    
    print(r2)
    
  } else {
    
    cat("\nWARNING: No secondary models converged.\n")
  }
  
  # ==============================================================
  # 23. SPATIAL RESIDUAL DIAGNOSTICS
  # ==============================================================
  
  # Exploratory Moran's I using approximate state centroids
  # and four nearest neighbors.
  
  coords <- data.frame(
    state = c(state.name, "District of Columbia"),
    
    lon = c(
      state.center$x,
      -77.0369
    ),
    
    lat = c(
      state.center$y,
      38.9072
    )
  )
  
  set.seed(20261202)
  
  spatial <- list()
  
  for (y in 2024:2026) {
    
    zz <- diag_main[
      diag_main$year == y &
        diag_main$model == "all",
    ]
    
    zz <- merge(
      zz,
      coords,
      by = "state"
    )
    
    n <- nrow(zz)
    
    if (n < 6) next
    
    rad <- pi / 180
    
    lat <- zz$lat * rad
    
    lon <- zz$lon * rad
    
    cosd <- outer(
      sin(lat),
      sin(lat)
    ) +
      
      outer(
        cos(lat),
        cos(lat)
      ) *
      
      cos(
        outer(lon, lon, "-")
      )
    
    distance <- acos(
      pmin(pmax(cosd, -1), 1)
    )
    
    diag(distance) <- Inf
    
    W <- matrix(0, n, n)
    
    for (i in seq_len(n)) {
      
      W[
        i,
        order(distance[i, ])[1:4]
      ] <- 1
    }
    
    W <- 1 * ((W + t(W)) > 0)
    
    W <- W / rowSums(W)
    
    moran <- function(x) {
      
      x <- x - mean(x)
      
      if (sum(x^2) == 0) {
        return(NA_real_)
      }
      
      n / sum(W) *
        sum(W * outer(x, x)) /
        sum(x^2)
    }
    
    observed <- moran(zz$pearson)
    
    if (!is.finite(observed)) next
    
    simulated <- replicate(
      999,
      moran(sample(zz$pearson))
    )
    
    expected <- -1 / (n - 1)
    
    spatial[[as.character(y)]] <- data.frame(
      year = y,
      n = n,
      
      Moran_I = observed,
      
      expected = expected,
      
      p_permutation = (
        1 + sum(
          abs(simulated - expected) >=
            abs(observed - expected)
        )
      ) / 1000,
      
      neighbors =
        "Symmetrized four nearest state centroids"
    )
  }
  
  if (length(spatial) > 0) {
    
    export_csv(
      do.call(rbind, spatial),
      "17_spatial_residual_diagnostics"
    )
    
    cat("\nSPATIAL RESIDUAL DIAGNOSTICS\n")
    
    print(do.call(rbind, spatial))
  }
  
  # ==============================================================
  # 24. PUBLICATION FIGURES
  # ==============================================================
  
  pdf(
    file.path(out, "Figures.pdf"),
    width = 10,
    height = 8
  )
  
  # Figure 1: National vaccination coverage.
  
  aplot <- annual # full historical series, as shown in manuscript Figure 1
  
  par(mar = c(7, 5, 4, 2))
  
  plot(
    seq_len(nrow(aplot)),
    aplot$official_national_coverage,
    
    type = "o",
    pch = 19,
    lwd = 2,
    col = "#17647A",
    
    xaxt = "n",
    
    ylim = range(
      c(
        95,
        aplot$official_national_coverage
      ),
      na.rm = TRUE
    ) + c(-1, 1),
    
    xlab = "",
    ylab = "National MMR coverage (%)",
    
    main = "National kindergarten MMR coverage"
  )
  
  axis(
    1,
    at = seq_len(nrow(aplot)),
    labels = aplot$school_year,
    las = 2
  )
  
  abline(h = 95, lty = 2, col = "gray40")
  
  # Figure 2: State-level coverage.
  
  z <- latest[latest$valid, ]
  
  z <- z[order(z$coverage, decreasing = TRUE), ]
  
  par(mar = c(5, 12, 4, 2))
  
  barplot(
    z$coverage,
    names.arg = z$state,
    horiz = TRUE,
    las = 1,
    cex.names = 0.65,
    
    xlim = c(0, 100),
    
    col = ifelse(
      z$coverage < 95,
      "#BB614D",
      "#17647A"
    ),
    
    xlab = "MMR coverage (%)",
    
    main = "State-level MMR coverage, 2025-2026"
  )
  
  abline(v = 95, lty = 2)
  
  # Figure 3: Largest state vaccination deficits.
  
  z <- head(
    latest[latest$valid, ],
    15
  )
  
  z <- z[order(z$deficit), ]
  
  barplot(
    z$deficit,
    names.arg = z$state,
    horiz = TRUE,
    las = 1,
    cex.names = 0.8,
    col = "#17647A",
    
    xlab =
      "Estimated additional documented vaccinations",
    
    main = "Largest vaccination deficits, 2025-2026"
  )
  
  # Figure 4: Lorenz curve.
  
  par(mar = c(5, 5, 4, 2))
  
  x <- sort(
    latest$deficit[latest$valid]
  )
  
  if (sum(x) > 0) {
    
    plot(
      seq(0, 1, length.out = length(x) + 1),
      
      c(0, cumsum(x) / sum(x)),
      
      type = "l",
      lwd = 2,
      col = "#17647A",
      
      xlab = "Cumulative share of jurisdictions",
      
      ylab = "Cumulative share of vaccination deficits",
      
      main = "Lorenz curve of absolute deficits"
    )
    
    abline(0, 1, lty = 2)
  }
  
  # Figure 5: Balanced historical vaccination deficits.
  
  par(mar = c(7, 5, 4, 2))
  
  plot(
    seq_len(nrow(ba)),
    ba$deficit,
    
    type = "o",
    pch = 19,
    lwd = 2,
    
    col = "#17647A",
    xaxt = "n",
    
    xlab = "",
    
    ylab = "Estimated vaccination deficit",
    
    main = "Historical deficits: balanced cohort panel"
  )
  
  axis(
    1,
    at = seq_len(nrow(ba)),
    labels = ba$school_year,
    las = 2
  )
  
  # Figure 6: Enrollment-normalized deficits.
  
  plot(
    seq_len(nrow(ba)),
    ba$deficit_per100,
    
    type = "o",
    pch = 19,
    lwd = 2,
    
    col = "#17647A",
    xaxt = "n",
    
    xlab = "",
    
    ylab = "Deficit per 100 kindergartners",
    
    main = "Enrollment-normalized vaccination deficits"
  )
  
  axis(
    1,
    at = seq_len(nrow(ba)),
    labels = ba$school_year,
    las = 2
  )
  
  # Figures 7-9: Coverage and reported measles incidence.
  
  par(mar = c(5, 5, 4, 2))
  
  for (y in 2024:2026) {
    
    d <- joined[
      joined$year == y &
        is.finite(joined$cases_per_million) &
        !is.na(joined$coverage),
    ]
    
    if (nrow(d) > 2) {
      
      plot(
        d$coverage,
        d$cases_per_million,
        
        pch = 19,
        col = "#17647A",
        
        xlab =
          "Prior school-year MMR coverage (%)",
        
        ylab =
          "Reported measles cases per million",
        
        main = paste(
          y,
          "measles burden",
          if (y == 2026)
            "(year to date)"
          else ""
        )
      )
      
      abline(v = 95, lty = 2)
    }
  }
  
  dev.off()
  
  # ==============================================================
  # 25. REVISED LIKELIHOOD-BASED FOREST PLOT
  # ==============================================================
  
  z <- r[
    r$model == "all" &
      is.finite(r$lower95) &
      is.finite(r$upper95) &
      r$lower95 > 0,
  ]
  
  if (nrow(z) > 0) {
    
    pdf(
      file.path(
        out,
        "Main_Model_Forest.pdf"
      ),
      
      width = 9,
      height = 5
    )
    
    par(mar = c(5, 6, 4, 2))
    
    plot(
      z$IRR,
      seq_len(nrow(z)),
      
      xlim = range(
        c(
          1,
          z$lower95,
          z$upper95
        )
      ),
      
      ylim = c(
        0.5,
        nrow(z) + 0.5
      ),
      
      log = "x",
      
      yaxt = "n",
      
      xlab =
        "Incidence rate ratio (profile-likelihood 95% CI)",
      
      ylab = "",
      
      pch = 19,
      
      main = "Prior kindergarten MMR coverage shortfall"
    )
    
    axis(
      2,
      at = seq_len(nrow(z)),
      labels = z$year,
      las = 1
    )
    
    abline(v = 1, lty = 2)
    
    segments(
      z$lower95,
      seq_len(nrow(z)),
      z$upper95,
      seq_len(nrow(z)),
      lwd = 2
    )
    
    points(
      z$IRR,
      seq_len(nrow(z)),
      pch = 19,
      col = "#17647A"
    )
    
    dev.off()
  }
  
  # ==============================================================
  # 26. REGRESSION DIAGNOSTIC FIGURES
  # ==============================================================
  
  pdf(
    file.path(
      out,
      "Regression_Diagnostics.pdf"
    ),
    
    width = 9,
    height = 7
  )
  
  for (y in 2024:2026) {
    
    d <- diag_main[
      diag_main$year == y &
        diag_main$model == "all",
    ]
    
    if (nrow(d) < 2) next
    
    par(mfrow = c(2, 2))
    
    plot(
      d$fitted,
      d$pearson,
      
      pch = 19,
      
      xlab = "Fitted counts",
      
      ylab = "Pearson residuals",
      
      main = paste(y, "Pearson residuals")
    )
    
    abline(h = 0, lty = 2)
    
    plot(
      d$fitted,
      d$deviance,
      
      pch = 19,
      
      xlab = "Fitted counts",
      
      ylab = "Deviance residuals",
      
      main = paste(y, "Deviance residuals")
    )
    
    abline(h = 0, lty = 2)
    
    plot(
      d$observed,
      d$fitted,
      
      pch = 19,
      
      xlab = "Observed cases",
      
      ylab = "Fitted cases",
      
      main = paste(y, "Observed versus fitted")
    )
    
    abline(0, 1, lty = 2)
    
    plot(
      seq_len(nrow(d)),
      d$cooks_distance,
      
      type = "h",
      
      xlab = "Jurisdiction index",
      
      ylab = "Cook's distance",
      
      main = paste(y, "Approximate influence")
    )
    
    abline(
      h = 4 / nrow(d),
      lty = 2,
      col = "red"
    )
  }
  
  dev.off()
  
  # ==============================================================
  # 27. FINAL QUALITY-CONTROL REPORT
  # ==============================================================
  
  cat("\n=================================================\n")
  cat("FINAL QUALITY CONTROL\n")
  cat("=================================================\n")
  
  cat(
    "\nBalanced jurisdictions:",
    length(complete_states),
    "\n"
  )
  
  cat(
    "\nBalanced accumulated deficit:",
    sum(bal$deficit),
    "\n"
  )
  
  cat(
    "\nMain models with failed confidence profiles:",
    sum(r$CI_method == "Profile failed"),
    "\n"
  )
  
  cat(
    "\nMain models with missing LRT p-values:",
    sum(is.na(r$LRT_p)),
    "\n"
  )
  
  if (exists("r2", inherits = FALSE)) {
    
    cat(
      "\nSecondary models with failed profiles:",
      sum(r2$CI_method == "Profile failed"),
      "\n"
    )
  }
  
  cat(
    "\n2026 cases represent incomplete surveillance.\n"
  )
  
  cat(
    "\n2025 population is used as a proxy for 2026.\n"
  )
  
  cat(
    "\nZero-exemption scenarios are assumptions,",
    "not independently confirmed observations.\n"
  )
  
  cat(
    "\nHistorical cohort deficits do not measure",
    "current biological susceptibility.\n"
  )
  
  cat(
    "\nEcological associations do not establish",
    "individual-level or causal relationships.\n"
  )
  
  cat(
    "\nSpatial residual diagnostics are exploratory.\n"
  )
  
  cat(
    "\nLeave-one-out models report likelihood-ratio",
    "p-values without confidence interval profiling.\n"
  )
  
  cat(
    "\nConfirm official surveillance cutoff,",
    "reporting definitions and elimination status",
    "before publication.\n"
  )
  
  cat("\nR SESSION INFORMATION\n")
  
  print(sessionInfo())
  
  cat("\nANALYSIS FINISHED\n")
}

# ================================================================
# 28. RUN THE COMPLETE ANALYSIS
# ================================================================

run_analysis()

message(
  "Analysis completed. Results saved in: ",
  normalizePath(out)
)

# 29. TARGETED PROFILE REPAIR (base R; independent replication)
# Targeted NB2 profile-likelihood repair; uses the existing revised R outputs.
# Run from the research folder or select 10_lagged_analysis_dataset.csv.
# Base R only. Original results are never overwritten.
local({
  path <- file.path(out, '10_lagged_analysis_dataset.csv')
  stopifnot(file.exists(path))
  folder <- dirname(path)
  d <- read.csv(path, stringsAsFactors = FALSE)
  cols <- c('cases','population','nme','hidden_gap')
  stopifnot(all(c('year','state',cols) %in% names(d)))
  d <- d[d$year == 2026 & complete.cases(d[,cols]), ]
  stopifnot(nrow(d)==46, sum(d$cases)==5670, all(d$population>0),
            !anyDuplicated(d$state))
  y <- d$cases; x <- d$nme; z <- d$hidden_gap; off <- log(d$population)
  X <- cbind(1,x,z)
  fit <- function(X, offset, start) {
    objective <- function(b) {
      k <- length(b); theta <- exp(b[k]); eta <- drop(offset + X %*% b[-k])
      if (!is.finite(theta) || theta<=0 || any(!is.finite(eta)) || any(abs(eta)>650)) return(1e100)
      -sum(dnbinom(y, size=theta, mu=exp(eta), log=TRUE))
    }
    gradient <- function(b) {
      k <- length(b); theta <- exp(b[k]); eta <- drop(offset + X %*% b[-k]); mu <- exp(eta)
      g <- drop(crossprod(X,theta*(y-mu)/(theta+mu)))
      gt <- theta*sum(digamma(y+theta)-digamma(theta)+log(theta)-log(theta+mu)+1-(theta+y)/(theta+mu))
      -c(g,gt)
    }
    m <- optim(start,objective,gradient,method='BFGS',control=list(maxit=2000,reltol=1e-13))
    stopifnot(is.finite(m$value), max(abs(gradient(m$par)))<1e-4)
    m
  }
  m <- fit(X,off,c(log(sum(y)/sum(d$population)),0,0,log(.4)))
  b <- m$par
  cutoff <- qchisq(.95,1)
  # Profile one coefficient, re-estimating intercept, other slope and theta.
  profile <- function(a,j) {
    other <- setdiff(seq_len(ncol(X)),j)
    fixed <- fit(X[,other,drop=FALSE],off+a*X[,j],b[c(other,length(b))])
    2*(fixed$value-m$value)
  }
  result <- do.call(rbind,lapply(2:3,function(j){
    fn <- function(a) profile(a,j)-cutoff
    stopifnot(fn(b[j]-.5)>0,fn(b[j]+.5)>0,fn(b[j])<0)
    lo <- uniroot(fn,c(b[j]-.5,b[j]),tol=1e-9)$root
    hi <- uniroot(fn,c(b[j],b[j]+.5),tol=1e-9)$root
    stopifnot(abs(fn(lo))<1e-5,abs(fn(hi))<1e-5)
    data.frame(year=2026,model='reported_complete_case: nme+hidden_gap',
      term=c('nme','hidden_gap')[j-1],n=nrow(d),cases=sum(y),IRR=exp(b[j]),
      lower95=exp(lo),upper95=exp(hi),LRT_p=pchisq(profile(0,j),1,lower.tail=FALSE),
      theta=exp(tail(b,1)),logLik=-m$value,CI_method='Profile likelihood; theta refitted')
  }))
  stopifnot(abs(m$value-224.893654232087)<1e-5)
  oldpath <- file.path(folder,'15_PAC_exemption_models.csv')
  stopifnot(file.exists(oldpath))
  old <- read.csv(oldpath,stringsAsFactors=FALSE)
  for(i in seq_len(nrow(result))) {
    ix <- which(old$year==result$year[i] & old$model==result$model[i] & old$term==result$term[i])
    stopifnot(length(ix)==1, abs(old$IRR[ix]-result$IRR[i])<1e-4,
              abs(old$LRT_p[ix]-result$LRT_p[i])<1e-5)
    for(nm in intersect(names(old),c('IRR','lower95','upper95','LRT_p','theta','logLik','CI_method'))) old[ix,nm] <- result[i,nm]
  }
  write.csv(result,file.path(folder,'18_repaired_profile_validation.csv'),row.names=FALSE)
  write.csv(old,file.path(folder,'15_PAC_exemption_models_FINAL.csv'),row.names=FALSE)
  print(result,row.names=FALSE)
  cat('\nProfile repair completed; original CSV retained.\n')
})

# 30. Final output validation
final <- read.csv(file.path(out,"15_PAC_exemption_models_FINAL.csv"))
stopifnot(all(is.finite(final$lower95)), all(is.finite(final$upper95)),
          all(is.finite(final$LRT_p)))
cat("Final secondary intervals complete.\n")
```
